# Video-derived biomechanical function reflects whole-body MRI composition in neuromuscular disease

**DOI:** 10.64898/2026.12.07.26369899

**Authors:** Audrey S. Chun, Anna M. Yao, Shelby Vogt-Domke, Sydney C. Covitz, Parker S. Ruth, Anoosha Pai S, Jade He, Raj Attariwala, Melina Rogers, Evert O. Wesselink, Kenneth A. Weber, John W. Day, Constance M. de Monts, Tina Duong

## Abstract

Quantitative muscle MRI detects disease-related changes in neuromuscular disorders (NMDs), yet how these changes translate into functional impairment remains unclear. Function is commonly assessed using timed function tests (TFTs), which reduce performance to completion time and overlook compensatory movement strategies, obscuring the relationship between muscle pathology and function. Linking MRI-derived muscle composition to video-derived kinematics may clarify how compositional changes alter movement and inform more sensitive, mechanistically meaningful clinical trial endpoints. We examined whether smartphone video-derived kinematic features reflect muscle-specific fat fraction (FF) and provide information beyond TFTs. Twenty-one ambulatory adults with facioscapulohumeral muscular dystrophy (FSHD, n=10) and GNE myopathy (n=11) underwent Dixon MRI and markerless motion capture using OpenCap during four functional tasks: 10-meter walk, 10-meter walk/run, five-times sit-to-stand, and Timed Up and Go. Sixteen clinician-selected kinematic features were mapped *a priori* to the muscle groups expected to drive them, and associations with volume-weighted composite FF were assessed using partial Spearman correlations adjusted for diagnosis. After Benjamini-Hochberg correction, three of 16 feature-muscle pairings were significantly associated with FF: running hip flexion-extension range of motion (ROM) (ρ = −0.76), running peak knee flexion (ρ = −0.66) and sit-to-stand stance width (ρ = 0.64). Kinematic features and stopwatch times correlated similarly with FF, and stance width remained associated with FF after adjusting for sit-to-stand completion time (ρ = 0.59). Exploratory comparisons suggested disease-specific associations consistent with each disease’s pattern of muscle involvement. These findings support video-derived kinematics, anchored to MRI-based muscle pathology, as potential digital outcome measures for NMD clinical trials.

## 1 Introduction

Neuromuscular diseases (NMDs) are a heterogeneous group of conditions that lead to progressive muscle degeneration and loss of motor function [1]. Ongoing therapeutic development in NMDs is hindered by slow and heterogeneous disease progression and insensitive trial endpoints [2], [3], which makes treatment effects difficult to detect within the duration of a clinical trial. There remains a need for sensitive, accessible biomarkers that capture disease progression and its impact on patient function for clinical care and evaluation of treatment response.

Quantitative magnetic resonance imaging (MRI) captures disease-specific patterns of muscle atrophy and fat replacement, and is increasingly used to monitor disease progression and evaluate treatment response [4], [5]. In particular, Dixon (chemical-shift) imaging quantifies intramuscular fat fraction (FF) and can detect compositional muscle changes before measurable functional decline [6], [7], [8]. However, MRI is resource-intensive, costly, and not readily available in many clinical settings [9], limiting its accessibility for longitudinal assessments. Furthermore, while MRI quantifies compositional muscle pathology, it does not directly measure how these changes translate into functional impairment.

Traditional timed function tests (TFTs), such as the 10-meter walk and five-times sit-to-stand, are widely used to assess functional performance in NMDs [10]. However, these measures reduce complex motor performance to a single completion time, overlooking subtle changes in movement and compensatory strategies. Because compensation can preserve completion time, two individuals may record the same time with different movement patterns and different underlying muscle involvement. Smartphone-based markerless motion capture offers an accessible complement for more comprehensive characterization of functional movement. OpenCap [11] (Stanford University, 2023) quantifies joint-level kinematics and biomechanical features, such as joint excursions, trunk motion, and sway from smartphone videos, with demonstrated repeatability supporting its potential for longitudinal monitoring [12], [13], [14]. Prior work in facioscapulohumeral muscular dystrophy (FSHD) and myotonic dystrophy (DM) demonstrated that OpenCap can reproduce conventional TFT outcomes and identify disease-specific gait and upper-limb movement patterns [15]. Linking MRI-derived muscle composition with video-derived kinematics may reveal how muscle-specific pathology manifests in functional movement, informing the development of more sensitive and mechanistically meaningful outcome measures for clinical trials.

Here, we focus on two disorders with distinct clinical and imaging presentations: FSHD, characterized by progressive and often asymmetric weakness predominantly affecting the facial, scapular, and upper-arm muscles, with variable trunk and lower extremities involvement [16], [17], [18]; and GNE myopathy, a distal myopathy characterized by lower extremity weakness, foot drop, and relative quadriceps sparing [19]. MRI demonstrates selective and asymmetric fat replacement in FSHD, particularly involving the shoulder girdle, trunk, and lower extremities [17], [18], whereas GNE myopathy shows selective involvement of the anterior lower-leg muscles and hamstrings, with relative preservation of the vastus lateralis [19], [20]. These distinct patterns of muscle fat replacement provide an opportunity to investigate whether MRI-kinematic associations reflect disease-specific patterns of muscle sparing and degeneration.

Relating high-dimensional kinematic features to MRI FF remains challenging. Functional movements involve multiple muscle groups, and individuals with muscle weakness often adopt compensatory strategies that alter movement patterns [21]. For example, in FSHD, trunk muscle fat replacement has been associated with impaired balance [22]and increased upper-body oscillation during gait [23]; in GNE myopathy, foot drop is accompanied by an out-toed stance [24]. Comparisons across numerous kinematic features and MRI measures may also produce spurious associations and reduce interpretability, particularly in small cohorts [25]. To address these challenges, we used clinician-informed feature selection to constrain comparisons to biomechanically relevant pairs of kinematic features and muscle groups. This approach provides a structured framework for evaluating whether video-derived kinematic features reflect muscle-specific fat replacement and how these relationships may be influenced by disease-related movement adaptations.

In this study, we compared MRI-derived FF to video-derived kinematic features from four functional tasks in ambulatory adults with FSHD and GNE myopathy. Muscles were segmented using MuscleMap [26], validated by a neuromuscular radiologist, and summarized as the volume-weighted FF of functional muscle groups. Using clinician-informed feature selection, kinematic features were matched to the muscle groups expected to drive the corresponding movements (prime movers). We investigated whether (1) kinematic features reflect FF in their prime movers, (2) if these features relate to composite FF as strongly as task completion time and add information beyond conventional TFTs, and (3) if these relationships differ between FSHD and GNE myopathy consistent with their patterns of muscle sparing. This cross-sectional study links smartphone-based motion analysis to MRI-derived muscle pathology as a first step towards establishing accessible, mechanistically informed digital biomarkers of functional impairment for NMD clinical trials.

## 2 Materials and Methods

### 2.1 Participants

Ambulatory adults with neuromuscular disease were recruited from the Stanford Neuromuscular Clinic (Palo Alto, CA, USA) between 2024 and 2026. Study procedures were approved by the Stanford University Institutional Review Board (IRB #23888), and all participants provided written informed consent prior to participation. Participants were included for analysis if they had at least one whole-body MRI and one OpenCap session within the same study visit.

### 2.2 MR Image Acquisition and Processing

Whole-body MRI was acquired on a 3T GE Signa Premier (GE HealthCare, Waukesha, WI, USA) at the Lucas Center for Imaging, Stanford University, using a multi-station 3D LAVA-Flex two-point Dixon sequence. The acquisition protocol for the GNE cohort was adapted from a whole-body imaging protocol developed by Springbok Analytics (Charlottesville, VA, USA), with site-specific modifications to slice thickness and table positions to introduce inter-station overlap and mitigate signal fall-off at station boundaries. The FSHD cohort followed the MOVE + protocol (v4, Sep 8, 2022) developed by AMRA Medical AB (Linköping, Sweden). The two protocols differed in acquisition parameters, including flip angle, acquisition matrix, and slice thickness (5 mm for GNE and 3 mm for FSHD lower extremity imaging). Whole-body imaging was performed in three segments (trunk, lower body, and upper extremities), each consisting of multiple overlapping axial acquisition stations to ensure continuous anatomical coverage. Signal reception was achieved using a combination of GE AIR coils, the integrated posterior array, and a dedicated head/neck receive coil, depending on anatomical coverage. Breath-hold acquisitions were performed at selected thoracic and abdominal stations to minimize respiratory motion artifacts. For this study, MRI analysis was restricted to the lower abdomen through the toes, comprising six axial acquisition stations per participant. Scanner-reconstructed water and fat images from individual stations underwent quality control, fat-water swap correction, N4 bias-field correction using ANTs [27], and overlap-based intensity normalization. Adjacent stations were then stitched into continuous 3D water and fat volumes using a custom pipeline with FSL [28]. Additional acquisition parameters and preprocessing details are provided in Supplementary Methods, Section 1.1.

#### 2.2.1 Muscle Segmentation and Fat Fraction Calculation

The processed MR images were segmented using the MuscleMap Toolbox (v1.2) [26], [29]. Segmentations underwent three rounds of manual quality control: (1) initial correction by trained raters (EW, KW), (2) edits guided by a neuromuscular radiologist (RA) and performed by AY and AC, and (3) final validation by RA (Figure 1).

**Figure 1.**
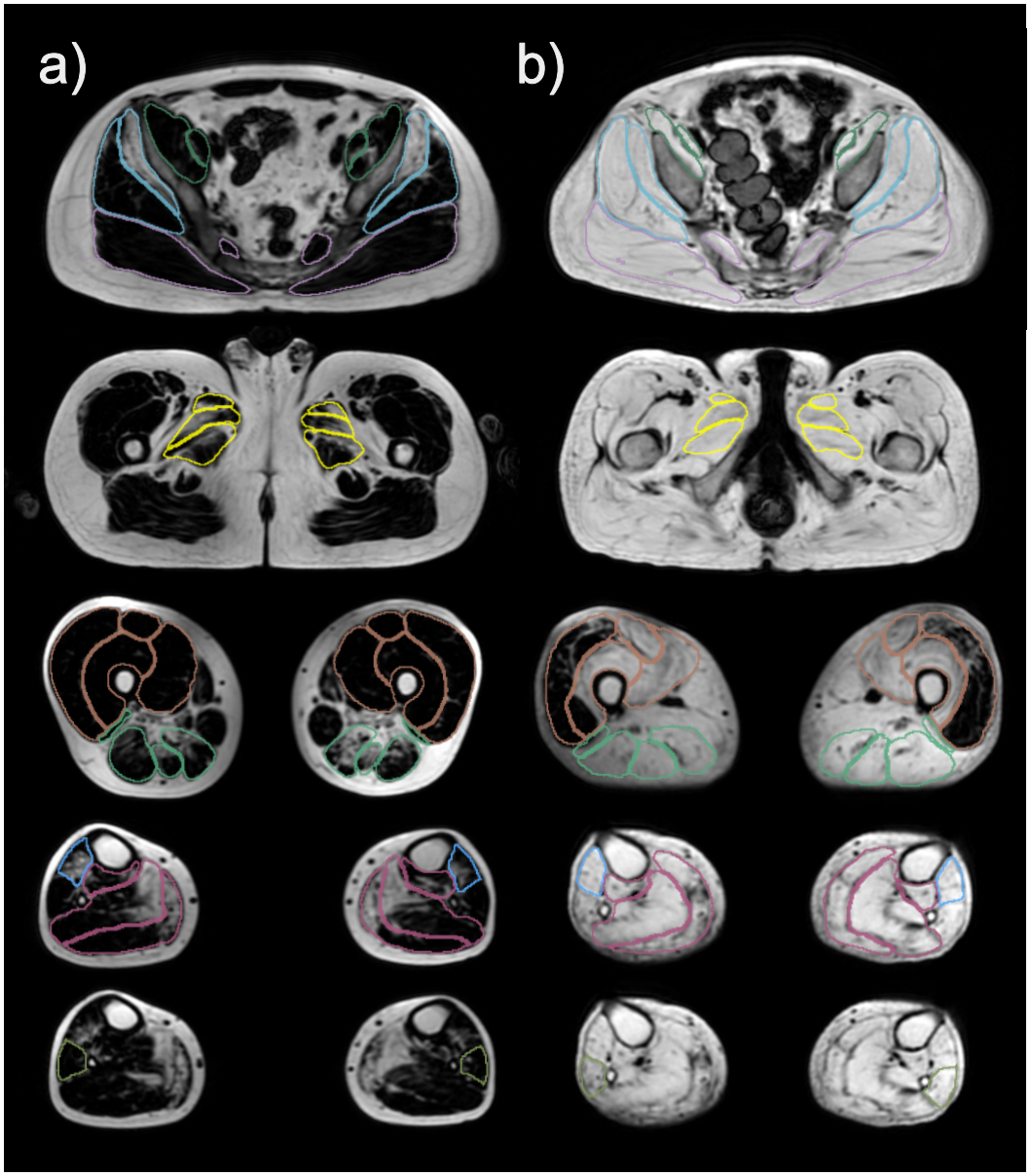
Representative MuscleMap segmentations on axial Dixon fat images from NMD participants with (a) mild and (b) severe fat replacement. Rows, top to bottom: pelvis, proximal thigh, mid-thigh, proximal calf, distal calf. On fat images, preserved muscle appears dark, whereas fat-replaced muscle appears bright, as do subcutaneous fat and bone marrow. Contours indicate muscle groups: light blue, hip abductors; green, hip flexors; purple, hip extensors; yellow, hip adductors; orange, knee extensors; aqua, knee flexors; blue, dorsiflexors; magenta, plantarflexors; light green, foot evertors.

Muscle volume was calculated as voxel count × voxel volume. FF was constructed voxel-wise as FF = S_fat_ /(S_fat_ + S_water_) × 100%, where S_fat_ and S_water_ are the Dixon fat- and water-signal intensities [30], and muscle FF was the mean voxel FF within each label.

Muscles were grouped by primary biomechanical function: hip flexors, hip extensors, hip abductors, hip adductors, knee extensors, knee flexors, dorsiflexors, plantarflexors and foot evertors (Figure 1, Supplementary Table 1). Two neuromuscular physical therapists (CDM, TD) verified the groupings. For each functional group, and for each set of groups mapped to a kinematic feature (Section 2.3.1), we computed a volume-weighted composite FF so that each muscle contributed in proportion to its size:

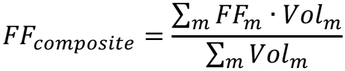

This is equivalent to the mean voxel FF across the pooled muscles. We averaged this metric across left and right sides.

### 2.3 OpenCap Video Acquisition and Kinematic Features

Participants performed the following movement tasks: 10-meter walk test (10MWT, comfortable pace), 10-meter walk/run test (10MWRT, maximal pace), five-times sit-to-stand (5xSTS), and Timed Up and Go around a cone (TUG). A detailed description of each task and the extracted kinematic features can be found in Supplementary Tables 2 and 3. Timed function test (TFT) times were recorded by experienced clinician raters using a stopwatch.

Videos were captured at 60Hz using OpenCap on iPhones and iPods set on two or three tripods in a hallway at the Stanford Neuromuscular Clinic. Prior validation has shown that OpenCap’s accuracy did not differ between two- and three-camera setups [11]. Video recordings were processed with OpenCap [11], which estimates three-dimensional anatomical key points from synchronized videos using HRNet [31] for pose estimation and computes joint kinematics with an OpenSim musculoskeletal model, without physical markers. Kinematic features were computed using a Python pipeline adapted from Ruth et al, 2025 [15]. Trials were excluded if low-quality recording caused sync errors or if the patient could not complete the task due to physical ability. Thus, data availability varied by task (Supplementary Table 4).

#### 2.3.1 Feature Selection and Clinician Mapping

To reduce the parameter space of possible MRI-kinematic comparisons and map each video-based feature to a mechanistic muscle target, OpenCap features were specified *a priori* by two neuromuscular physical therapists (TD, CDM). For each task (10MWT, 10MWRT, 5xSTS, TUG), the clinicians completed a structured worksheet (Supplementary Table 3). They first divided the task into functional phases (e.g., loading response, midstance, push-off, mid-swing and terminal swing for gait) and identified the primary muscle groups driving each phase in typical healthy movement. Next, they described the compensation expected when those muscle groups are weak or have high FF. For each expected deficit or compensation, they proposed two to four candidate kinematic features, drawn from previously validated features [15] and OpenSim joint angles summarized as range of motion or angular velocity (if the compensation was expected to be speed-based). Finally, they recorded the expected direction of change for each feature relative to typical movement. Only the turn portion was analyzed for TUG since the gait and sit-to-stand phases duplicate the 10MWT and 5xSTS, respectively.

From these candidates, the clinicians retained 16 features based on clinical judgement. This selection used kinematic data only, and was informed by comparison with OpenCap data from unaffected controls (n=43, [15]). Each retained feature was mapped to the muscle groups whose weakness is expected to produce the change, and was paired with the composite FF of those groups (Section 2.2.1). These 16 pairings and their expected directions were fixed before any MRI-kinematics correlations were computed, and define the pre-specified pairings tested in the primary analysis.

### 2.4 Statistical Analysis

All analyses were performed in Python v3.13.5 using NumPy, SciPy, pandas, and statsmodels. Statistical significance was set at α=0.05. Reproducible code is available at <u>github.com/StanfordNM/mri-opencap</u>.

#### 2.4.1 Features versus mapped composites

Each feature was correlated with its clinician-mapped, volume-weighted composite FF by partial Spearman correlation controlling for diagnosis. P-values were Benjamini-Hochberg (BH) adjusted across the 16 features.

#### 2.4.2 Comparison with timed function tests

Extending Magruder et al. [32], we compared MRI to kinematic features and task completion time for two maximal-effort tasks (5xSTS, n=19; 10MWRT, n=16). Partial Spearman correlations controlling for diagnosis were computed between composite FF and the feature (ρ_OpenCap,FF_), and between composite FF and completion time (ρ_TFT,FF_). These were compared as Δ|ρ| = |ρ_OpenCap,FF_| − |ρ_TFT,FF_|, where Δ|ρ| > 0 favors OpenCap.

Incremental information was assessed by adjusting the feature-FF correlation for completion time (partial ρ with t-test p-values, BH-adjusted within each task). Uncertainty was estimated with a nonparametric bootstrap (10,000 resamples stratified by diagnosis) with 95% confidence intervals. Δ|ρ| was reported as the bootstrap median, and the two-sided bootstrap p-values were BH-adjusted within each task.

#### 2.4.3 FSHD versus GNE myopathy

The 5xSTS was pre-specified for comparison between diagnoses because it relies on muscles that are spared (less fat-replaced than other affected muscles) differently in each disease: quadriceps in GNE myopathy [19], [33] and hip flexors in FSHD [17]. This task also had the most complete data (FSHD n=10, GNE n=9) and three selected features mapping to the knee extensors. Group FF was compared with Mann-Whitney U tests (rank-biserial r), and BH-adjusted across the nine groups. Within each diagnosis, we computed (i) Spearman correlations between each 5xSTS feature and its composite FF, and (ii) between knee-extensor FF and the FF of the other eight groups. Fisher-z 95% confidence intervals were calculated for each correlation using the Bonett-Wright standard error [34]. The difference ρ_FSHD_ − ρ_GNE_ was assessed with Zou confidence intervals [35] and z-test, with a diagnosis-label permutation test (10,000 permutations) as a sensitivity analysis. Given the small per-diagnosis n, these analyses were exploratory.

## 3 Results

### 3.1 Participants

21 ambulatory adults were included: 10 with FSHD and 11 with GNE myopathy (Table 1). Participants with GNE myopathy were younger than those with FSHD (mean age 36.9 vs 49.1 y, p=0.051) and slower on the 10MWRT (mean 9.2 vs 5.4 s, p=0.008). Paired MRI and OpenCap sessions were completed within 10 days of each other. The cohort was predominantly male (9/10 FSHD, 8/11 GNE, p=0.586).

**Table 1.**
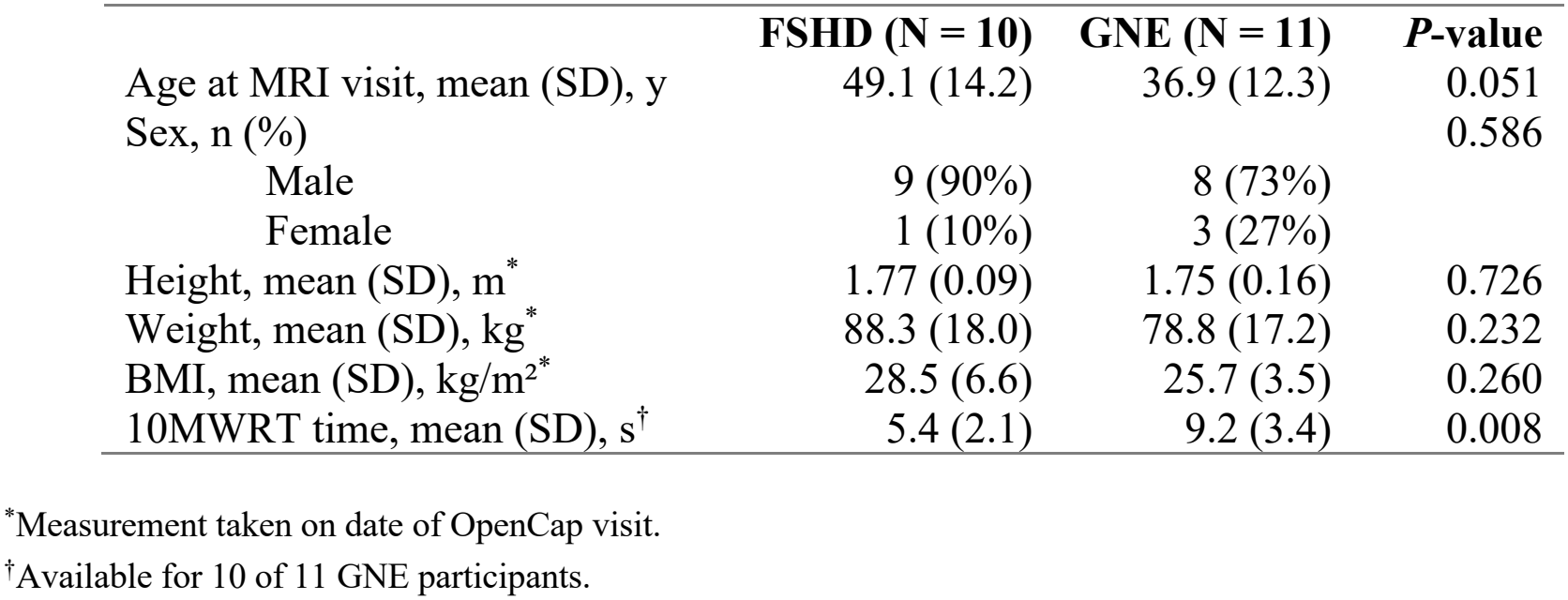
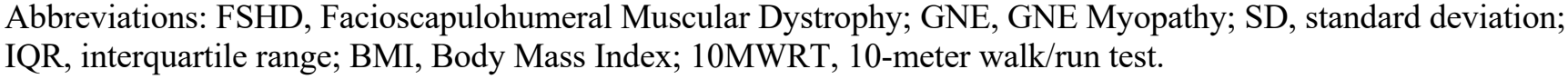
Demographic characteristics of participants.

|  | **FSHD (N = 10)** | **GNE (N = 11)** | ***P*-value** |
|---|---|---|---|
| Age at MRI visit, mean (SD), y | 49.1 (14.2) | 36.9 (12.3) | 0.051 |
| Sex, n (%) |  |  | 0.586 |
| Male | 9 (90%) | 8 (73%) |  |
| Female | 1 (10%) | 3 (27%) |  |
| Height, mean (SD), m<sup>*</sup> | 1.77 (0.09) | 1.75 (0.16) | 0.726 |
| Weight, mean (SD), kg<sup>*</sup> | 88.3 (18.0) | 78.8 (17.2) | 0.232 |
| BMI, mean (SD), kg/m<sup>2</sup><sup>*</sup> | 28.5 (6.6) | 25.7 (3.5) | 0.260 |
| 10MWRT time, mean (SD), s<sup>†</sup> | 5.4 (2.1) | 9.2 (3.4) | 0.008 |

<sup>\*</sup>Measurement taken on date of OpenCap visit.
<sup>†</sup>Available for 10 of 11 GNE participants.
Abbreviations: FSHD, Facioscapulohumeral Muscular Dystrophy; GNE, GNE Myopathy; SD, standard deviation; IQR, interquartile range; BMI, Body Mass Index; 10MWRT, 10-meter walk/run test.

### 3.2 Kinematic features vs fat fraction of clinician-mapped muscles

To investigate whether the OpenCap variables aligned with clinical expectations of muscle involvement, we assessed the partial correlation between each kinematic feature and its MRI composite. After FDR correction, 3 pre-specified features were associated with the FF of their clinician-mapped muscles (Supplementary Table 4, Figure 2).

**Figure 2.**
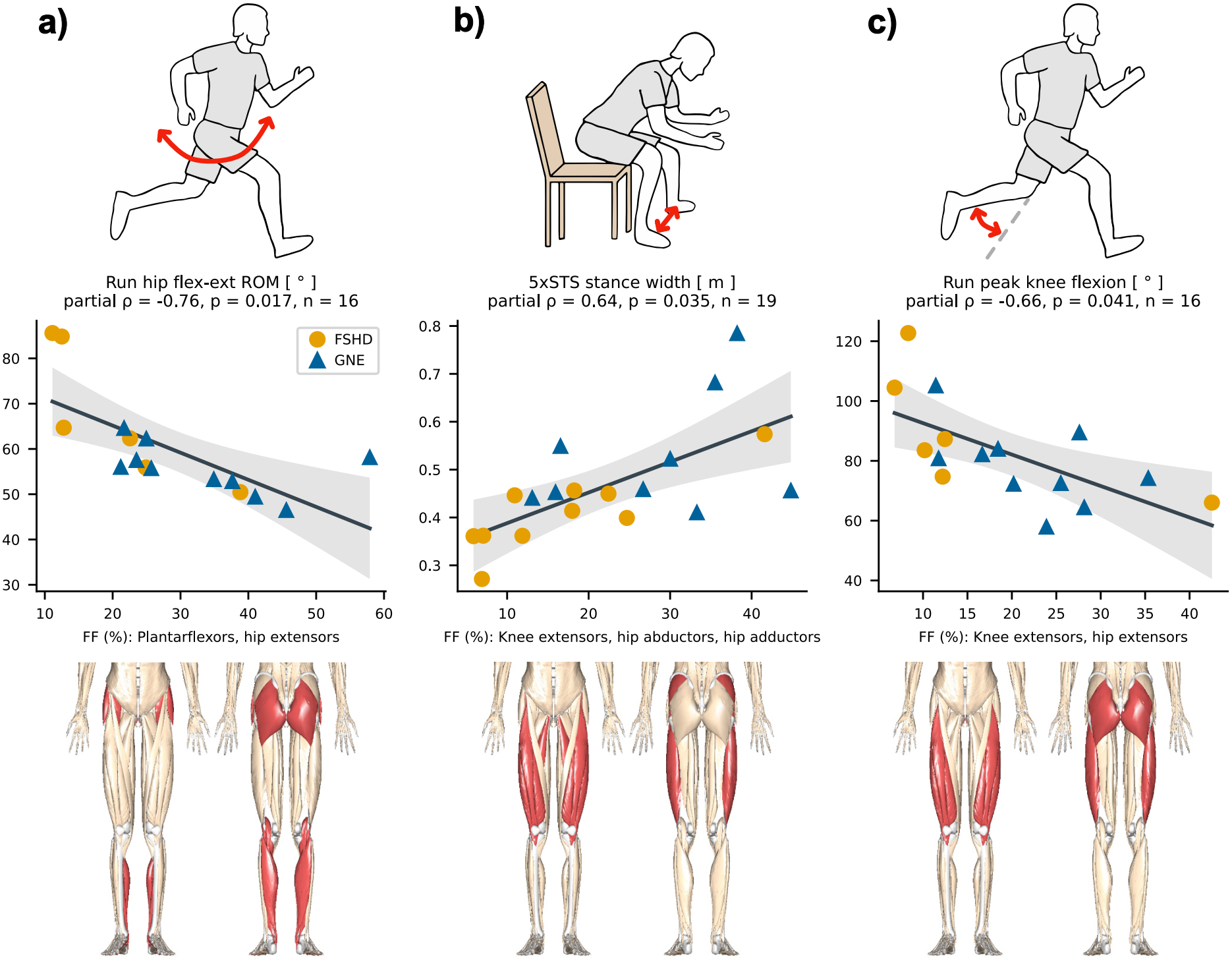
Kinematic features associated with fat fraction (FF) of their clinician-mapped muscle groups. (A) 10-m run hip flexion-extension range of motion, (B) five-times sit-to-stand stance width, (C) 10-m run peak knee flexion. Top: kinematic feature affected by weakness of the muscle groups, bottom: mapped muscle groups, middle: muscle composite FF versus kinematic feature. For each correlation, the line of best fit with a 95% confidence interval is shown. Orange circles denote FSHD and blue triangles denote GNE. Panel titles give the partial ρ (controlled for diagnosis), FDR-adjusted p, and n. Muscle models in the left column were created using Anatomography from BodyParts3D (The Database Center for Life Science, CC BY-SA, [36]).

Higher composite FF was associated with smaller hip flexion-extension ROM (ρ = −0.76, p=0.017) and less peak knee flexion (ρ = −0.66, p=0.041) during the 10MWRT, and with wider stance (ρ = 0.64, p=0.035) during the 5xSTS (Figure 2). These three features, and 12 of the 16 features, matched the clinician-predicted direction (Supplementary Table 4). No 10MWT or TUG turn feature was significantly associated with its mapped composite FF.

### 3.3 Kinematic features vs timed function tests as correlates of fat fraction

Within the same participants, kinematic features and the corresponding TFT correlated with composite FF (Figure 3). In the 5xSTS task, the magnitude of the kinematic feature’s correlation with composite FF was equal to or larger than that of completion time for all four features (bootstrap Δ|ρ| = 0.01 to 0.30), most clearly for stance width (ρ = 0.64 vs. 0.30; Supplementary Table 5). Completion time was itself only weakly related to FF in this task (ρ = 0.27 to 0.39; all 95% CIs included zero). In the 10MWRT, time correlated more strongly with FF than four of six features (Δ|ρ| = −0.19 to −0.24), whereas hip flexion-extension ROM and peak knee flexion, the two OpenCap features with the strongest FF associations for this task (Supplementary Table 4), matched or exceeded it (Δ|ρ| = 0.07 and 0.12). No significant difference in correlation strength was detected for any of the ten features.

**Figure 3.**
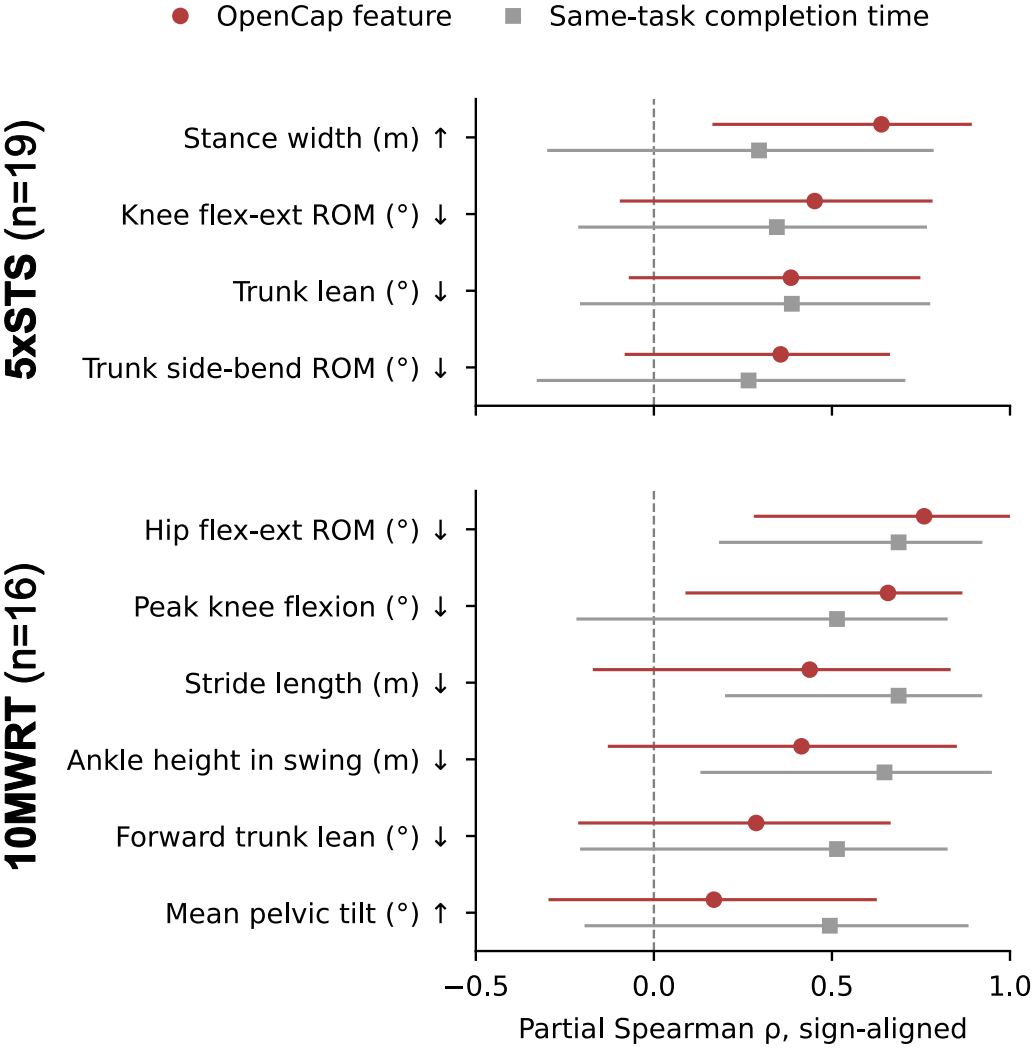
Association of kinematic features and TFTs with composite fat fraction (FF) for the 5xSTS (n=19) and 10MWRT (n=16) tasks. Red dots show each kinematic feature’s association with the FF of its mapped muscle groups, and gray squares show the association between same-task completion time and that same FF. Arrows indicate the direction in which each feature changed with higher FF (↓ decreased, ↑ increased), and correlations are plotted without sign for comparison across rows. Bars show bootstrap 95% confidence intervals. Gray squares vary within a task because each row uses its own mapped muscle groups.

**Figure 4.**
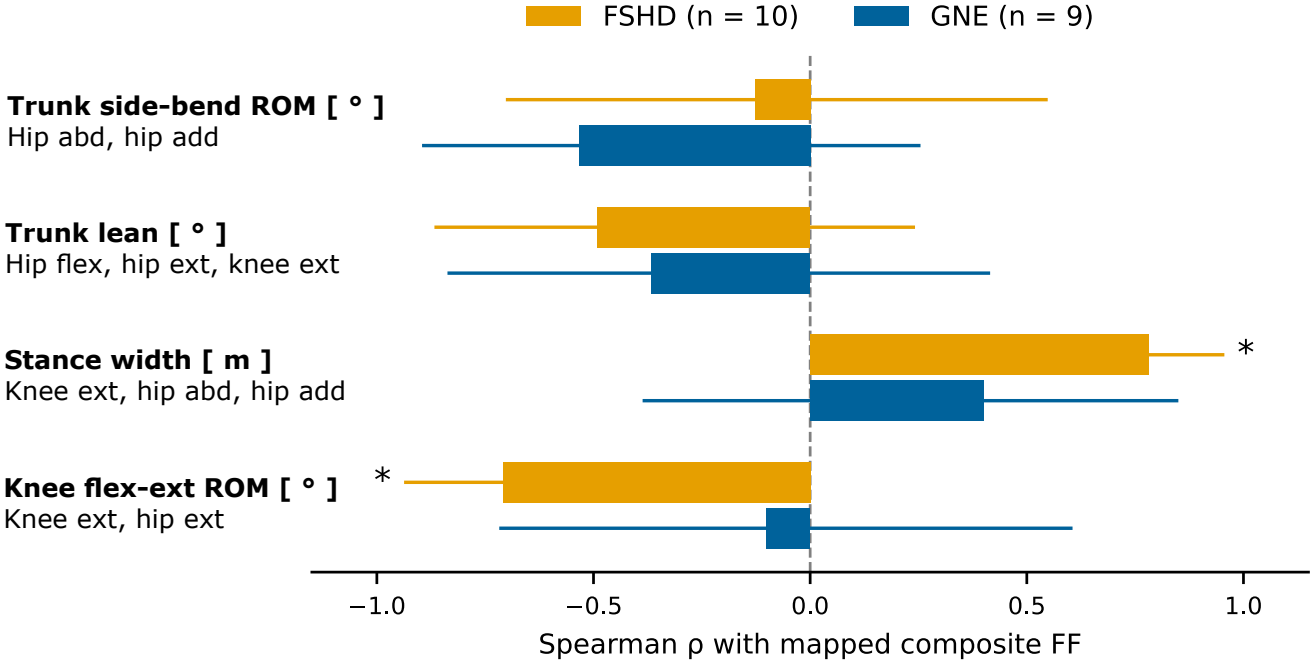
Associations between 5xSTS kinematic features and composite fat fraction (FF) in FSHD and GNE. Bars show the Spearman ρ between each feature and the composite FF of its clinician-mapped muscle groups (listed beneath each feature). Whiskers show Fisher-z 95% confidence intervals. Asterisks indicate that the interval excludes zero.

We next examined whether the associations between kinematic features and composite FF persisted after additionally adjusting the partial correlations for same-task completion time (Supplementary Table 6). For the 5xSTS features, the partial correlations changed little: stance width went from 0.64 to 0.59, and knee flexion-extension ROM remained at −0.45. Across both tasks, stance width was the only feature whose CI continued to exclude zero after adjustment (ρ = 0.59 [0.06, 0.89], p = 0.048). In the 10MWRT, the associations for hip flexion-extension ROM (−0.76 to −0.64) and peak knee flexion (−0.66 to −0.50) were attenuated with their directions preserved, although their CIs included zero (hip ROM [−1.00, 0.06], p = 0.082; peak knee flexion [−0.84, 0.05], p = 0.214). Attenuation was greatest for stride length and ankle height in swing, the two features for which 10MWRT completion time showed the stronger FF correlation, with adjusted correlations of ρ = 0.27 and 0.04, respectively.

### 3.4 Disease-specific coupling in FSHD and GNE myopathy

To contextualize the between-disease comparison, we compared FF across the nine muscle groups in the 5xSTS cohort (Supplementary Table 7). Median FF was higher in GNE myopathy in all nine groups, and the difference remained significant after correction for the hip flexors (36.9% vs 7.3%, p=0.008) and hip adductors (66.6% vs 16.2%, p=0.006; Supplementary Table 7), whereas knee-extensor FF was similar (median 13.7% GNE vs 12.3% FSHD, p=0.60), consistent with relative quadriceps sparing in GNE myopathy [19], [33]. In FSHD, the hip flexors were the group with the lowest FF (median 7.3%), consistent with hip flexor sparing in FSHD [18].

In the 5xSTS, knee flexion-extension ROM was associated with its composite in FSHD (ρ = −0.71 [−0.94, −0.06]) but not in GNE myopathy (ρ = −0.10 [−0.72, 0.61]), as was stance width (0.78 [0.20, 0.96] vs 0.40 [−0.39, 0.85]). Trunk lean showed similar, moderate association in both cohorts (−0.49 vs. −0.37), so the predicted weaker coupling of hip-flexor features in FSHD was not observed. These comparisons are unaffected by the higher overall FF in GNE due to rank-based Spearman correlations within each cohort. No between-diagnosis difference was significant (Supplementary Table 8), and we interpret these results as exploratory given small n.

## 4 Discussion

In this study, we asked whether smartphone video-derived kinematic features reflect MRI-derived FF in the muscles expected to drive each movement, in two NMDs with distinct patterns of muscle fat replacement. Three of 16 clinician-specified kinematic features were significantly associated with composite FF of their mapped muscle groups, all from maximal-effort tasks, and 12 of 16 changed in the predicted direction. Kinematic features and stopwatch times were comparably related to FF, and 5xSTS stance width retained its association after accounting for time. Exploratory comparisons suggested that MRI-kinematic coupling depends on each disease’s pattern of muscle involvement, consistent with relative quadriceps sparing in GNE myopathy. Together, these results suggest that video-derived kinematics capture MRI-based muscle pathology and complement timed function tests.

Each kinematic feature associated with composite FF reflected an altered movement pattern consistent with the functional role of the muscles showing higher FF. Smaller hip flexion-extension ROM during running was associated with higher plantarflexor and hip-extensor FF, consistent with the coordinated roles of these muscle groups in generating propulsion at push-off [37], [38]. Similarly, reduced peak knee flexion in swing was associated with higher knee and hip extensor FF, consistent with the contributions of these muscle groups to swing-phase mechanics [37]. Wider sit-to-stand stance was associated with higher knee-extensor and hip abductor and adductor FF, potentially reflecting an adaptation to increase the base of support and maintain mediolateral stability during the rise.

Features from maximal-effort tasks (10MWRT, 5xSTS) were associated with composite FF, while features from the self-paced 10MWT and the TUG turn were not (Supplementary Table 4). Maximal effort pushes performance toward the strength ceiling where it is limited by muscle capacity, whereas a comfortable pace leaves reserve for compensation and adds variability [39], [40]. The same logic underlies stride velocity 95^th^ centile (SV95C), a wearable measure of a patient’s fastest strides in daily life that is now qualified as a primary endpoint in ambulatory Duchenne muscular dystrophy [41]. Kinematic features from maximal-effort tasks may therefore be more informative for tracking muscle state, i.e.,10MWRT kinematics are more informative than 10MWT kinematics.

Kinematic features and stopwatch times were comparably related to composite FF (Figure 3, Supplementary Table 5), but how informative completion time was depended on the task. In the 5xSTS, completion time was only weakly related to FF (all 95% CIs included zero), and every kinematic feature’s correlation was equal to or larger than that of time. This mirrors the weak link between 5xSTS time and MRI reported in healthy adults by Magruder et al. [32], who found an OpenCap-derived knee extension moment strongly linked to MRI. One explanation is that completion time reflects the combined output of affected and compensating muscles: participants may preserve their time by recruiting less-affected muscle groups, making time less sensitive to fat replacement in the prime movers. In the 10MWRT, time was already moderately to strongly related to composite FF (ρ = 0.49 to 0.69), consistent with previous findings [42], [43], and was the stronger correlate for four of six features. No difference was significant.

Adjusting for completion time showed where kinematics added information (Supplementary Table 6). In the 10MWRT, stride length and ankle height in swing lost their association, as expected for determinants of gait speed [37], [38], and hip flexion-extension ROM and peak knee flexion were attenuated but kept their sign. In the 5xSTS, associations barely changed, and stance width remained associated with composite FF (partial ρ = 0.59 [0.06, 0.89]), indicating that this feature encodes information not already captured by time alone. Features capturing lost movement, such as shorter strides and smaller joint excursions, likely share variance with speed, whereas stance width reflects a compensatory strategy.

Because compensation can preserve completion time while changing how a task is performed, strategy features such as stance width may capture muscle involvement that time misses. Two of the four features that moved against the predicted direction, 5xSTS trunk lean and trunk side-bend, decreased rather than increased with higher FF (ρ = −0.39 and −0.36). Reduced trunk lean may reflect a compensatory strategy: with weaker ankle stabilizers (tibialis anterior, gastrocnemius), participants may be unable to tolerate the anterior weight shift needed for extensor propulsion, and instead keep their center of mass over a widened base of support, consistent with stance width retaining information beyond completion time. With 16-19 participants, these comparisons are exploratory. Larger samples would allow us not only to establish whether the kinematic features examined here provide information beyond completion time, but also to explore other kinematic features that may capture complementary aspects of function.

The MRI-kinematic coupling showed disease-specific patterns partly aligned with known patterns of muscle sparing, although no between-disease difference was significant. In the 5xSTS, knee flexion-extension ROM was coupled to its composite in FSHD (ρ = −0.71) but not in GNE myopathy (ρ = −0.10). Knee-extensor FF was similar across cohorts but low relative to the hip and distal muscles in GNE myopathy, so a quadriceps-driven feature may not follow overall severity in this disease. With about ten participants per cohort, only very large differences were detectable, and disease-specific kinematic feature selection should be tested in larger cohort studies.

This study has several limitations. Sample sizes were small, as is typical of rare-disease studies, and varied by task. We were underpowered to detect significant between-disease differences or differences in correlation strength between kinematic features and TFTs. Only ambulatory adults were included, which may limit generalization to non-ambulatory and pediatric NMD populations. The cohort was sex-imbalanced (17 of 21 male), likely reflecting recruitment rather than disease epidemiology [44], [45]. Cohorts differed in age by about 12 years, which we did not adjust for given the small sample; partial correlations were adjusted for diagnosis, which also accounts for differences in MRI protocol (Supplementary Section 1.1). MRI was restricted to pelvic and lower-extremity muscles, excluding upper-limb tasks important in FSHD and the trunk muscles that likely contribute to 5xSTS trunk lean and side-bend; trunk involvement is a key determinant of balance in FSHD [22]. Few participants achieved a true run (a flight phase without double support) in the 10MWRT, particularly in the slower GNE cohort (Table 1), so some 10MWRT associations may reflect gait mode rather than kinematic differences within the same mode. Lastly, analyses were restricted to clinician-specified kinematic features, which limited multiple comparisons but may have missed informative features.

As recruitment and follow-up continue, we aim to test with longitudinal data whether these cross-sectional associations track with time. Specifically, we will test whether baseline FF predicts subsequent change in kinematic features, and whether changes in the two modalities track each other within patients. We will also examine contractile volume, which correlated strongly with strength and walking distance in GNE myopathy [46], and the spatial pattern of fat replacement, which may track function more closely than FF. Paired MRI and video data can also be used to pre-specify phase-specific compensation features not captured here, such as a momentum strategy (faster trunk flexion before seat-off) for knee-extensor weakness in the 5xSTS, or a hip-pull strategy at toe-off for plantarflexor weakness during gait. Relating these features to the FF of both the weak prime movers and the relatively preserved muscles that enable compensation would test whether compensation explains the weak link between completion time and FF. Muscles with intermediate FF, which show the fastest fat replacement in FSHD [47], may be the most informative targets. Future work will also add OpenCap kinetics and pair upper-extremity tasks (e.g., shoulder abduction, arm range of motion) with arm and trunk MRI.

## 5 Conclusion

Smartphone video-based kinematics reflected MRI-measured muscle FF in neuromuscular disease, particularly during maximal-effort tasks, and carried information comparable to conventional timed function tests. Stance width retained information beyond completion time, suggesting that kinematic features can capture compensation that time alone conceals. For trials in slowly progressing NMDs, these findings support three practical choices: (1) recording kinematics during maximal-effort tasks already used in clinical assessment; (2) reporting compensation-sensitive kinematic features alongside completion time; and (3) selecting features according to each disease’s pattern of muscle involvement. Longitudinal studies in larger cohorts are needed to establish reliability and responsiveness to change.

The association between video-derived kinematics and MRI-measured fat replacement supports their use as candidate digital outcome measures. Methodologically, pairing the two modalities offers a framework for linking movement features to the muscles that produce them; clinically, the features provide an objective record of how patients move, not only how fast. Because OpenCap requires only a smartphone, these features can be collected far more frequently than MRI. Once validated, they could be recorded at every trial visit, with MRI reserved for periodic confirmation: giving slowly progressing NMD trials a measure of function that is both accessible and grounded in muscle pathology.

## Ethical standards

Study procedures were approved by the Stanford University Institutional Review Board (IRB #23888) and conducted in accordance with the Declaration of Helsinki and the Belmont Report. All participants provided written informed consent prior to participation.

## Acknowledgements

We gratefully thank the patients and their families who participated and volunteered their time, as well as the Stanford Neuromuscular group of investigators, coordinators and therapists. We thank Sarah Ismail, Lin Karman, Nathan Hageman, and Sabrina Salvatore for their efforts on OpenCap and MRI data collection.

## Author contributions

AC: Conceptualization, Formal analysis, Investigation, Methodology, Project administration, Software, Visualization, Writing - original draft

AY: Data curation, Formal analysis, Investigation, Methodology, Software, Validation, Visualization, Writing - original draft

SVD: Data curation, Validation, Writing - original draft

SC: Conceptualization, Data curation, Software, Validation, Writing - review & editing

PR: Software, Validation, Writing - review & editing

AP: Conceptualization, Writing - review & editing

JH: Conceptualization, Writing - review & editing

RA: Data curation, Validation, Writing - review & editing

MR: Software, Writing - review & editing

EW: Resources, Validation, Writing - review & editing

KW: Resources, Validation, Writing - review & editing

JD: Funding, Writing - review & editing

CdM: Conceptualization, Data curation, Investigation, Writing - review & editing

TD: Conceptualization, Funding, Methodology, Supervision, Validation, Writing - review & editing

## Data availability statement

De-identified MRI data (stitched water and fat volumes and MuscleMap segmentations) and OpenCap kinematic outputs analyzed in this study are available on Zenodo (zenodo.org/records/24912223) under restricted access to protect participant privacy. Access will be granted upon request to researchers at academic or non-profit institutions for non-commercial research. Analysis code is openly available at github.com/StanfordNM/mri-opencap.

