## Supplementary Material for "Video-derived biomechanical function reflects whole-body MRI composition in neuromuscular disease"

#### 1 Supplementary Methods

##### 1.1 Image Acquisition and Processing

Whole-body MRI was acquired on a 3T GE Signa Premier scanner (GE HealthCare, Waukesha, WI, USA) at the Lucas Center for Imaging, Stanford University, using a multi-station 3D LAVA-Flex two-point Dixon sequence. The GNE cohort followed an adapted Springbok Analytics (Charlottesville, VA, USA) protocol, with site-specific modifications to slice thickness and table positions to provide a nominal inter-station overlap of 15 mm. This overlap limited the effects of signal fall-off at station boundaries and facilitated subsequent image stitching. The FSHD cohort followed the MOVE+ protocol (AMRA Medical AB, Linköping, Sweden; v4, September 8, 2022). Representative lower-extremity acquisitions for the GNE and FSHD cohorts used repetition times (TR) of 4.10 and 4.36 ms, flip angles of 12° and 10°, phase FOVs of 75% and 80%, phase acquisition matrices of 288 and 384, and slice thicknesses of 5 and 3 mm, respectively. Both acquisitions used a reconstructed phase matrix of 512.

Imaging was performed in three segments: lower body (feet-first supine), trunk (head-first supine), and bilateral upper extremities (imaged separately with participants laterally offset to center each arm within the field of view [FOV]). Receive coils included GE AIR coils, the integrated posterior array, and a dedicated head/neck receive coil, with configurations selected according to anatomical coverage. Each segment consisted of multiple overlapping axial acquisition stations to ensure continuous anatomical coverage. Station positions were adjusted as needed to accommodate individual anatomy. Breath-hold acquisitions were performed at selected thoracic and abdominal stations to minimize respiratory motion artifacts. Water-only, fat-only, in-phase, and out-of-phase images were reconstructed on the scanner. The present analysis was restricted to images covering the lower abdomen through the toes.

A custom preprocessing pipeline was developed using Bash and Python, incorporating Flywheel, dcm2niix, ANTs, and FSL. DICOM images were automatically transferred from the scanner to Flywheel (Flywheel, Minneapolis, MN, USA), where they underwent de-identification and conversion to NIfTI using Flywheel DICOM-to-NIfTI gear incorporating dcm2niix [48]. Each examination underwent quality control for missing or duplicated stations, incorrect station ordering, motion artifacts, fat-water swaps, and inconsistent overlap. DICOM table positions and NIfTI spatial coordinates were used to verify superior–inferior station ordering and determine actual inter-station overlap rather than assuming a fixed overlap. Following fat-water swap correction, water-only and fat-only images underwent separate N4 bias-field correction using ANTs [27] and overlap-based intensity normalization to minimize inter-station intensity differences. Adjacent stations were stitched using overlap trimming or weighted blending, depending on overlap consistency and residual boundary artifacts. Trimming removed redundant slices, while weighted blending provided smoother intensity transitions across overlapping regions. Localized reconstruction errors or persistent fat-water swaps were corrected using registration-based replacement when necessary. The corrected stations were combined into continuous 3D water and fat volumes using a custom pipeline incorporating FSL [28] for subsequent muscle segmentation and FF quantification.

##### 1.2 OpenCap Acquisition Protocol

Videos were captured using the OpenCap application on $7^{th}$ generation iPods (Apple, Cupertino, CA), $12^{th}$ generation Pro iPhones (Apple, Cupertino, CA) and tripods at Stanford Neuromuscular Clinic. Recording was done in the clinic hallway space, approximately 3 meters by 12 meters. Tripods were placed approximately 3 meters apart. Although this was the best configuration achievable within the constraints of the clinical environment, this set-up was narrower than the space recommended by OpenCap. Camera set up was increased to three cameras following guidance issued by the OpenCap team to prevent limb occlusion in smaller collection spaces where a 45° camera angle cannot be achieved in a clinic space constrained by hallway dimensions; with recordings up to 2024 using two cameras, and 2024 to 2026 using the three-camera setup. Calibration was performed as per OpenCap guidance, with an A4 paper sized 35mm checkerboard placed at a 90° angle perpendicular to the ground approximately 3 meters from the camera, and with participants in a neutral standing pose. Clinicians were provided with a scoring sheet detailing the task cue scripts, described in Supplementary Table 2. Participants were instructed to raise their hand in the air before starting the task to provide an anchor for video synchronization. Participants were instructed to wear clothing that did not restrict movement, such as athletic shorts and t-shirts in basic colors excluding black. Appropriate modifications to avoid overly loose clothing that would obscure important anatomical markers were performed, such as rolling pants up or providing knee-high hospital scrubs to wear. Footwear were sneakers (14), sneakers with L anterior toe lift (1) and barefoot (6).

### 2 Supplementary Results

**Supplementary Table 1.** Full list of segmented muscles and clinician muscle groupings.

| Muscle region | Muscle function | Muscle |
|---|---|---|
| Hip Flexors | Hip Flexors | Iliacus |
| | | Tensor Fascia Latae |
| | | Sartorius |
| | | Pectineus |
| | | Psoas Major |
| Hip Extensors | Hip Extensors | Gluteus Maximus |
| | | Piriformis |
| | | Obturator Internus |
| | | Obturator Externus |
| | | Gemelli & Quad. Femoris |
| Hip Abductors | Hip Abductors | Gluteus Medius |
| | | Gluteus Minimus |
| Hip Adductors | Hip Adductors | Adductor Magnus |
| | | Adductor Longus |
| | | Adductor Brevis |
| | | Gracilis |
| Anterior Thigh | Knee Extensors | Rectus Femoris |
| | | Vastus Lateralis |
| | | Vastus Intermedius |
| | | Vastus Medialis |
| Posterior Thigh | Knee Flexors | Semimembranosus |
| | | Semitendinosus |
| | | Biceps Femoris (Long) |
| | | Biceps Femoris (Short) |
| Anterior Leg | Dorsiflexors | Anterior Compartment |
| Posterior Leg | Plantarflexors | Soleus |
| | | Gastrocnemius |
| | | Deep Posterior Compartment |
| Lateral Leg | Foot Evertors | Lateral Compartment |

**Supplementary Table 2.** Description of functional tasks and the OpenCap features extracted.

| Task | Description | Cue |
| --- | --- | --- |
| 10-Meter Walk/Run Test (10MWRT) | As fast as able, run or walk 10 meters from standing cold start | Next we'll test how fast you can move. Start with your feet behind the line. First I will ask you to raise your hand in the air. Then, when I say go, I want you to move as fast as you can safely past the cones. If you are able to safely run, you may do so; if not, walk as fast as you can. Remember to go as fast as you can past the cones. We want you to give your best effort.<br>Raise arm → Ready, set, go! |
| 10-Meter Walk Test (10MWT) | At self-selected comfortable pace, walk 10 meters from standing cold start | This is a 10 meter walk test. Stand with your feet behind the line. First I will ask you to raise your hand in the air. Then, when I say go, I want you to walk at your comfortable walking speed past the cones.<br>Raise arm → Ready, set, go! |
| 5-times Sit-To-Stand (5xSTS) | As fast as able, rise from chair and sit down again five times with arms crossed over chest | This is a five-time-sit-to-stand test. Sit as far back in the chair as possible with your feet flat on the floor. Keep your arms crossed over your chest. When I say go, I want you to stand up and sit back down five times as quickly as possible. I will count out loud while you do these. Make sure you come to a full upright standing position and touch your bottom to the chair every time. Go as fast as you can without using your arms.<br>Ready, set, go! |
| Timed Up and Go (TUG) | As fast as able, stand up, walk 3 meters, turn around a cone, walk back, and sit down | This is a timed up-and-go test. Sit as far back in the chair as possible with your feet flat on the floor. Start with your arms on the armrests. When I say go, stand up, then walk as fast as you can around the cone, return to the chair and sit down. Try not to use your arms to push off unless you have to. You can walk fast, but do not run or skip.<br>Ready, set, go! |

**Supplementary Table 3. Condensed clinician worksheet.** A selected feature’s mapped muscle groups are the groups whose deficit produces a change in the feature. Final selected features bolded here and described in Supplementary Table 4.

| Task | Phases of movement | Primary muscle group contributor for normal movement | What happens if those muscle groups are atrophied/infiltrated? | Candidate kinematic features |
| --- | --- | --- | --- | --- |
| 10MWRT | Loading (foot contact → peak stance knee flexion) | Knee extensors, hip extensors | Increased trunk lean; knee locked in extension; less stance knee flexion | **Forward trunk lean**, trunk lean angle, knee flexion-extension, **peak knee flexion** |
| 10MWRT | Midstance (peak knee flexion → heel rise) | Hip abductors, plantarflexors | Pelvic drop and lateral trunk lean; crouch from weak plantarflexors; shorter, wider steps | Stride length, hip adduction (peak-to-peak), trunk side-bend, center-of-mass sway, pelvis list, trunk lean |
| 10MWRT | Push-off (heel rise → toe-off) | Plantarflexors, hip extensors | Less terminal hip extension and toe-off plantarflexion; early hip-flexor pull-off; shorter stride | **Hip flexion-extension ROM**, **stride length**, ankle dorsi/plantarflexion, running speed |
| 10MWRT | Initial swing (toe-off → max knee flexion) | Hip flexors, dorsiflexors | Circumduction, hip hiking, lateral or backward trunk lean; slower limb advance | **Mean pelvic tilt**, hip flexion-extension, hip adduction, trunk lean |
| 10MWRT | Mid-swing (max knee flexion → tibia vertical) | Hip flexors, dorsiflexors | Steppage or circumduction to clear the foot; foot drop | **Ankle height in swing**, knee flexion-extension, hip flexion-extension |
| 10MWRT | Terminal swing (tibia vertical → heel contact) | Knee flexors, hip extensors | Early, uncontrolled knee extension; shorter steps | Knee flexion-extension, stride length |
| 10MWT | Same phases (gait cycle) as 10MWRT | Knee extensors; hip abductors; plantarflexors; hip flexors, dorsiflexors; knee flexors | As for 10MWRT | **Ankle height in swing**, **peak plantarflexion**, **hip adduction range**, **center-of-mass sway** |
| 5xSTS | Flexion momentum (trunk flexion → seat-off) | Hip flexors, dorsiflexors | Fast trunk flexion to build momentum | **Trunk lean**, trunk flexion-extension, stance width |
| 5xSTS | Rise (seat-off → full extension) | Knee extensors, hip extensors | More trunk lean; wider stance | **Stance width**, hip flexion-extension, trunk lean |
| 5xSTS | Standing (upright stability) | Hip abductors, adductors, extensors | Lumbar hyperextension; trunk sway; pelvic drop | **Trunk side-bend ROM**, trunk flexion-extension, pelvis tilt |
| 5xSTS | Stand-to-sit (controlled descent) | Knee extensors, hip extensors | Uncontrolled descent | **Knee flexion-extension ROM** |
| TUG | Turn (turn → deceleration) | Hip abductors, plantarflexors, foot evertors | Extra steps, trunk sway, arm use for balance; slower turn | **Turn angular velocity**, **turn trunk side-bend ROM**, maximum turn angular velocity, ankle dorsi/plantarflexion |

**Supplementary Table 4. Partial Spearman correlations between each pre-specified kinematic feature and the volume-weighted fat fraction (FF) of its clinician-mapped muscle groups**, controlling for diagnosis. P-values are BH-adjusted across the 16 features.

| Task | Kinematic Feature | Muscle groups in composite | n | Partial ρ | *P*-value | Expected direction given deficit in composite muscle group | Direction concordance |
|---|---|---|---|---|---|---|---|
| 10MWRT | Hip flexion-extension ROM [ ° ] | Plantarflexors, hip extensors | 16 | **−0.759** | **0.017** | ↓ less terminal hip ext. | True |
| 10MWRT | Peak knee flexion [ ° ] | Knee extensors, hip extensors | 16 | **−0.657** | **0.041** | ↓ | True |
| 10MWRT | Stride length [ m ] | Plantarflexors, hip extensors | 16 | −0.438 | 0.222 | ↓ shorter | True |
| 10MWRT | Ankle height in swing [ m ] | Hip flexors, plantarflexors | 16 | −0.414 | 0.222 | ↓ | True |
| 10MWRT | Forward trunk lean [ ° ] | Knee extensors, hip extensors | 16 | −0.287 | 0.399 | ↓ less lean | True |
| 10MWRT | Mean pelvic tilt [ ° ] | Hip flexors, hip extensors | 16 | 0.168 | 0.627 | ↑ more anterior | True |
| 10MWT | Peak plantarflexion [ ° ] | Plantarflexors, dorsiflexors | 18 | 0.465 | 0.192 | ↑ foot drop | True |
| 10MWT | Center-of-mass sway [ m/s ] | Hip abductors | 18 | 0.413 | 0.222 | ↑ | True |
| 10MWT | Ankle height in swing [ m ] | Dorsiflexors, hip flexors | 18 | 0.3 | 0.351 | ↑ steppage | True |
| 10MWT | Hip adduction range [ ° ] | Hip abductors | 18 | −0.034 | 0.897 | ↑ | False |
| 5xSTS | Stance width [ m ] | Knee extensors, hip abductors, hip adductors | 19 | **0.639** | **0.035** | ↑ wider | True |
| 5xSTS | Knee flexion-extension ROM [ ° ] | Knee extensors, hip extensors | 19 | −0.451 | 0.192 | ↓ | True |
| 5xSTS | Trunk lean [ ° ] | Hip flexors, hip extensors, knee extensors | 19 | −0.385 | 0.222 | ↑ more lean | False |
| 5xSTS | Trunk side-bend ROM [ ° ] | Hip abductors, hip adductors | 19 | −0.356 | 0.235 | ↑ | False |
| TUG Cone | Turn trunk side-bend ROM [ ° ] | Hip abductors, plantarflexors | 16 | 0.187 | 0.621 | ↑ | True |
| TUG Cone | Turn angular velocity [ °/s ] | Hip abductors, plantarflexors | 16 | 0.053 | 0.897 | ↓ slower | False |

**Supplementary Table 5. Kinematic features versus same-task completion time (TFT) as correlates of muscle fat fraction (FF).** $\rho_{\text{OpenCap,FF}}$ and $|\rho_{\text{TFT,FF}}|$ are partial Spearman correlations, adjusted for diagnosis, between the composite FF of the clinician-mapped muscle groups and the OpenCap feature or the same-task completion time, with bootstrap 95% CIs. Positive $\rho$ means the measure increases with higher FF, and negative $\rho$ means it decreases. $\Delta|\rho| = |\rho_{\text{OpenCap,FF}}| - |\rho_{\text{TFT,FF}}|$ is reported as the bootstrap median. Positive $\Delta|\rho|$ means the OpenCap feature is more strongly related to FF than completion time is. A CI that excludes zero indicates that the two differ. P-values test $\Delta|\rho| = 0$ and are Benjamini-Hochberg corrected within each task.

| **Task** | Kinematic feature | **Mapped muscle groups** | **n** | $\rho_{\text{OpenCap, FF}}$ **[95% CI]** | $\rho_{\text{TFT, FF}}$ **[95% CI]** | $\Delta\lvert\rho\rvert$ **[95% CI]** | ***P*-value** |
|---|---|---|---|---|---|---|---|
| 5xSTS | Trunk side-bend ROM [ ° ] | Hip abductors, hip adductors | 19 | −0.36 [−0.66, 0.08] | 0.27 [−0.33, 0.71] | 0.05 [−0.43, 0.46] | 0.977 |
| 5xSTS | Trunk lean [ ° ] | Hip flexors, hip extensors, knee extensors | 19 | −0.38 [−0.75, 0.07] | 0.39 [−0.21, 0.78] | 0.01 [−0.54, 0.57] | 0.977 |
| 5xSTS | Stance width [ m ] | Knee extensors, hip abductors, hip adductors | 19 | 0.64 [0.16, 0.89] | 0.30 [−0.30, 0.79] | 0.30 [−0.23, 0.70] | 0.977 |
| 5xSTS | Knee flex-ext ROM [ ° ] | Knee extensors, hip extensors | 19 | −0.45 [−0.78, 0.10] | 0.35 [−0.21, 0.77] | 0.10 [−0.42, 0.57] | 0.977 |
| 10MWRT | Forward trunk lean [ ° ] | Knee extensors, hip extensors | 16 | −0.29 [−0.66, 0.21] | 0.51 [−0.21, 0.82] | −0.19 [−0.60, 0.25] | 0.562 |
| 10MWRT | Mean pelvic tilt [ ° ] | Hip flexors, hip extensors | 16 | 0.17 [−0.30, 0.63] | 0.49 [−0.19, 0.88] | −0.24 [−0.75, 0.39] | 0.562 |
| 10MWRT | Hip flex-ext ROM [ ° ] | Plantarflexors, hip extensors | 16 | −0.76 [−1.00, −0.28] | 0.69 [0.18, 0.92] | 0.07 [−0.44, 0.65] | 0.760 |
| 10MWRT | Peak knee flexion [ ° ] | Knee extensors, hip extensors | 16 | −0.66 [−0.87, −0.09] | 0.51 [−0.22, 0.82] | 0.12 [−0.15, 0.44] | 0.562 |
| 10MWRT | Stride length [ m ] | Plantarflexors, hip extensors | 16 | −0.44 [−0.83, 0.17] | 0.69 [0.20, 0.92] | −0.22 [−0.64, 0.08] | 0.562 |
| 10MWRT | Ankle height in swing [ m ] | Hip flexors, plantarflexors | 16 | −0.41 [−0.85, 0.13] | 0.65 [0.13, 0.95] | −0.22 [−0.65, 0.17] | 0.562 |

**Supplementary Table 6. Association of kinematic features with FF after accounting for completion time.** $\rho$ (OC, FF | diagnosis) is the partial Spearman correlation between the OpenCap feature and the composite FF, adjusted for diagnosis. $\rho$ (OC, FF | diagnosis, TFT) is the same correlation additionally adjusted for the same-task completion time, with its bootstrap 95% CI. A CI that excludes zero indicates that the feature carries information about FF beyond completion time. The change from the first $\rho$ to the second shows how much of the association is shared with completion time. P-values refer to the second $\rho$ and are Benjamini-Hochberg corrected within each task.

| **Task** | Kinematic feature | **n** | **ρ (OC, FF \| diagnosis)** | **ρ (OC, FF \| diagnosis, TFT)** | **95% CI** | ***P*-value** |
|---|---|---|---|---|---|---|
| 5xSTS | Trunk side-bend ROM [ ° ] | 19 | −0.36 | −0.32 | [−0.67, 0.11] | 0.209 |
| 5xSTS | Trunk lean [ ° ] | 19 | −0.38 | −0.43 | [−0.79, 0.04] | 0.111 |
| 5xSTS | Stance width [ m ] | 19 | 0.64 | 0.59 | [0.06, 0.89] | **0.048** |
| 5xSTS | Knee flex-ext ROM [ ° ] | 19 | −0.45 | −0.45 | [−0.77, 0.09] | 0.111 |
| 10MWRT | Forward trunk lean [ ° ] | 16 | −0.29 | −0.20 | [−0.70, 0.31] | 0.755 |
| 10MWRT | Mean pelvic tilt [ ° ] | 16 | 0.17 | 0.12 | [−0.41, 0.61] | 0.808 |
| 10MWRT | Hip flex-ext ROM [ ° ] | 16 | −0.76 | −0.64 | [−1.00, 0.06] | 0.082 |
| 10MWRT | Peak knee flexion [ ° ] | 16 | −0.66 | −0.50 | [−0.84, 0.05] | 0.214 |
| 10MWRT | Stride length [ m ] | 16 | −0.44 | 0.27 | [−0.50, 0.69] | 0.702 |
| 10MWRT | Ankle height in swing [ m ] | 16 | −0.41 | 0.04 | [−0.58, 0.61] | 0.893 |

**Supplementary Table 7. Fat fraction (FF) by muscle group and 5-times-sit-to-stand (5xSTS) coupling in FSHD and GNE.** Values are median [IQR]. Rank-biserial $r > 0$ means higher FF in GNE myopathy; p-values are BH-adjusted across the nine muscle groups.

| **Muscle group** | **FSHD (n = 10)** | **GNE (n=9)** | **Rank-biserial r** | ***P*-value** |
|---|---|---|---|---|
| Hip flexors | 7.3 [6.9, 13.1] | 36.9 [18.7, 57.8] | 0.87 | **0.008** |
| Hip extensors | 14.0 [12.2, 22.6] | 27.7 [19.5, 39.3] | 0.56 | **0.082** |
| Hip abductors | 23.9 [12.4, 30.8] | 44.9 [22.7, 66.6] | 0.56 | **0.082** |
| Hip adductors | 16.2 [8.3, 26.8] | 66.6 [42.9, 84.8] | 0.93 | **0.006** |
| Knee extensors | 12.3 [7.1, 17.0] | 13.7 [10.0, 17.5] | 0.16 | 0.596 |
| Knee flexors | 40.2 [25.4, 57.4] | 57.4 [33.4, 66.6] | 0.29 | 0.346 |
| Dorsiflexors | 29.6 [9.7, 54.8] | 57.5 [53.0, 61.3] | 0.49 | **0.102** |
| Plantarflexors | 16.7 [13.7, 32.2] | 35.0 [21.8, 42.8] | 0.49 | **0.102** |
| Foot evertors | 14.7 [12.5, 20.7] | 33.9 [19.0, 36.7] | 0.62 | **0.074** |

**Supplementary Table 8. 5xSTS within-diagnosis $\rho$, CIs, $\rho_{FSHD}$ - $\rho_{GNE}$.** Values are $\rho$ [95% CI] and were compared using a Z-test on Fisher-transformed correlations, with a diagnosis-label permutation test (10,000 permutations) giving concordant results.

| **Feature (composite)** | **FSHD (n = 10)** | **GNE (n=9)** | **Difference [95% CI]** | ***P*-value (z-test)** | ***P*-value (permutation)** |
|---|---|---|---|---|---|
| Trunk side-bend ROM (hip abductors, hip adductors) | −0.13 [−0.70, 0.55] | −0.53 [−0.90, 0.26] | 0.41 [−0.57, 1.17] | 0.42 | 0.47 |
| Trunk lean (hip flex, hip ext, knee ext) | −0.49 [−0.87, 0.24] | −0.37 [−0.84, 0.42] | −0.12 [−0.99, 0.75] | 0.79 | 0.80 |
| Stance width (knee ext, hip abductors, hip adductors) | 0.78 [0.20, 0.96] | 0.40 [−0.39, 0.85] | 0.38 [−0.35, 1.19] | 0.30 | 0.16 |
| Knee flexion-extension ROM (knee ext, hip ext) | −0.71 [−0.94, −0.06] | −0.10 [−0.72, 0.61] | −0.61 [−1.35, 0.29] | 0.18 | 0.22 |
| Knee-extensor FF vs FF of the other eight groups | 0.83 [0.32, 0.97] | 0.53 [−0.26, 0.90] | 0.30 [−0.33, 1.10] | 0.34 | 0.21 |
